# Confocal Flash Bleaching for Fundus-Controlled Dark Adaptometry: A Prospective Bleach-Calibration Study in Healthy Eyes

**DOI:** 10.64898/2026.12.10.26370131

**Authors:** Theresa Lipsky, Georg Ansari, Alberto Rosso, Chiara Rui, Silvia Gazzina, Ville-Pekka Seppä, Nicolas Feltgen, Kristina Pfau, Maximilian Pfau

**Affiliations:** Department of Ophthalmology, University Hospital Basel, Switzerland; Centervue SpA, Padua, Italy; iCare Finland Oy, Vantaa, Finland; Department of Ophthalmology, University Hospital Bonn, Germany

**Keywords:** Fundus-controlled dark adaptometry, dark adaptation, rhodopsin-bleach

## Abstract

**Purpose:** To validate a flash bleach protocol for fundus-controlled dark adaptometry and quantify its effective rhodopsin bleach and repeatability, as groundwork for a single-device workflow.

**Methods:** Twenty-five healthy participants (median age 27.3 years) underwent fundus-controlled dark adaptometry at 2°, 4°, and 6° temporal to the fovea (S-MAIA2) after three graded steady full-field luminances (18.8 or 67.0 / 267.1 / 531.2 scot cd·m⁻²; MonCvONE) and after a flash bleach (EIDON/MAIA3 imaging platform) with dilated pupils; 17 returned for undilated flash testing. Locus-specific Lamb – Pugh calibration curves converted flash-induced rod intercept times into equivalent steady full-field exposures. Repeatability was estimated by leave-one-exam-out cross-validation (118 exams per locus). Analyses focused on 4° and 6°.

**Results:** Rod intercept time increased monotonically with nominal bleach fraction, reaching 9.59 to 9.67 minutes across loci after the 531.2 scot cd·m⁻² luminance, matching published values for a similar retinal exposure. The dilated flash corresponded to nominal steady bleaches of 11.1% [95% credible interval 8.3, 14.4] at 4° and 14.8% [11.4, 18.8] at 6°. Undilated, it delivered 7.4% [95% credible interval 5.4, 10.1] at 4° and 10.5% [7.8, 14.0] at 6°. Cross-validated residuals were unbiased with 95% repeatability coefficients for rod intercept time of 3.69 and 3.23 minutes at 4° and 6°, versus 7.13 minutes at 2°.

**Conclusions:** Flash bleaching is feasible, delivers approximately 11% – 14% nominal rhodopsin bleach comparable to established steady protocols, and yields reproducible rod intercept times at 4° and 6°; measurements at 2° were less reliable. These data support a single-device dark adaptometry workflow.

## INTRODUCTION

Dark adaptometry measures how cone and rod sensitivity recover in darkness after a photobleach, which is particularly helpful for monitoring the earliest stages of macular disease.^1^ In contrast to steady-state light- and dark-adapted perimetry, dark adaptation can also reveal dynamic dysfunction. Isolated dynamic dysfunction is a hallmark of diseases affecting the interchange between the choroid and the retinal pigment epithelium, including age-related macular degeneration (AMD), Sorsby fundus dystrophy, pseudoxanthoma elasticum, and late-onset retinal degeneration.^2–7^ Since a correlation between slowed dark adaptation and the early stage of AMD has been demonstrated, the examination technique has since been further developed and established as a sensitive functional biomarker for the early detection of AMD.^2,8,9^

Representing the leading cause of vision loss in people over 55 years of age in industrialized countries, AMD remains a major focus in ophthalmology, with therapeutic options still limited.^10^ Because modern therapies increasingly target early disease, valid methods to detect AMD early and track its progression are essential.^11^ Conventional measures, like visual acuity or contrast sensitivity, frequently lack sensitivity to detect early changes in visual function. Precise measurement of dark adaptation is therefore valuable, because rod-mediated dark-adaptation deficits emerge before measurable loss of visual acuity or contrast sensitivity and before structural change.^12^

Several studies localize this early rod dysfunction to the parafovea, which worsens towards the fovea. Already in 1993, Steinmetz and coworkers reported delayed rod-mediated dark adaptation in AMD, testing as close as 3 degrees eccentricity, and postulated a gradient of increasing impairment toward the fovea, though without a quantitative analysis.^2^ Later studies confirmed this pattern at eccentricities of 4 degrees.^13^ However, quantitative data directly within the parafovea itself have remained unavailable, as conventional dark adaptometers require a bright fixation target that limits precise testing close to fixation. The brightness and size of the target can be reduced by using real-time fixation control, also called fundus tracking. This is a method used in microperimetry in which fundus images are continuously acquired by a scanning laser ophthalmoscope throughout the examination and registered to a baseline image, allowing eye movements to be compensated.^14^

Several dark-adaptometry devices have been developed, differing in their technical features. The commercially available MonCvONE (Metrovision, Pérenchies, France) provides different testing modules including dark adaptometry, but it does not include fundus tracking. Photobleaching with this device is only possible after pupil dilation and takes 5 minutes to achieve a nominal rhodopsin bleach of 59% (946 scot cd·m⁻²).^15^ The AdaptDx (MacuLogix, Harrisburg, PA, USA) and its newer version, the AdaptDx Pro, provide a flash bleach, which is better tolerated than prolonged bleaching protocols; however, neither device provides fundus tracking or individual stimulus placement.^16,17^ Fundus tracking is available with the MP-1 (Nidek, Gamagori, Japan); however, its workflow is not fully automated, which may limit its feasibility for large multicenter trials.^18^

In 2023 a fully automated fundus-controlled dark adaptometry workflow was developed using the S-MAIA2 device (iCare/CenterVue, Padova, Italy). This method provides constant fundus tracking, a fully automated workflow, two-color testing, enables precise stimulus placement, and has already been tested on AMD patients at 2° eccentricity of the fovea.^15,19^ However, the S-MAIA2 device has one major disadvantage for dark adaptometry: It cannot produce a photobleach, necessitating a second device for external bleaching.^15^

To address this unmet need, we aimed to evaluate whether a flash bleach source integrated into the MAIA3 fundus imaging platform could support a future single-device dark-adaptometry workflow, which features a fundus camera.^20^ Since a scotopic version of the MAIA3 is not yet available, we simulated this single-device workflow using an EIDON line-scanning ophthalmoscope for bleaching (the same photobleach as the MAIA3) and an S-MAIA2 for dark-adaptometry testing.^15^

Specifically, we aimed to (1) assess the rhodopsin bleach of the MAIA3’s line-scanning ophthalmoscope compared with established full-field bleaches, (2) determine whether pupil dilation affects the rhodopsin bleach, and (3) determine the test-retest reliability of repeated dark-adaptometry testing.

## METHODS

### Study Design

This prospective, monocentric, investigator-initiated study involved 25 healthy volunteers, recruited among the public and examined at the eye clinic of the University Hospital Basel. The study was approved by the ethics committee (BASEC ID: 2022-01243 [https://raps.swissethics.ch/]) and conducted in accordance with the Declaration of Helsinki. All participants received both written and oral information regarding the study procedures and gave written and informed consent prior to enrollment.

Inclusion criteria comprised age ≥18 years and absence of prior ocular surgery, trauma or disease that, in the investigator’s judgement, might confound visual function assessment. Uncomplicated cataract surgery, YAG laser capsulotomy and laser retinopexy were permitted and did not constitute exclusion criteria. The study eye was randomly selected.

### Clinical Examination and Imaging (performed on both eyes)

Participants underwent autorefraction, followed by assessment of best-corrected visual acuity and contrast sensitivity using the quantitative visual acuity and quick contrast sensitivity function protocols on the Manifold platform (Adaptive Sensory Technology, Lübeck, Germany). Retinal imaging was performed using the spectral-domain optical coherence tomography (SD-OCT; Heidelberg Spectralis OCT2, Heidelberg Engineering, Heidelberg, Germany), including two scans per eye: (1) a macular volume scan (30° × 25°, 121 B-scans, automatic real-time averaging = 25) and (2) an optic nerve head scan using the device’s preset Bruch’s membrane opening protocol.

### Dark Adaptometry (performed on the study eye only)

The pupil of the study eye was dilated with tropicamide 0.5% eyedrops. Between dark adaptometry runs, drops were re-administered to maintain maximal dilation throughout the session.

After dilation and patching of the study eye, a 20-minute dark-adaptation period (which can be considered sufficient in healthy eyes) followed. Then, the patch was removed from the study eye and was applied to the fellow eye. All participants underwent dark adaptometry after each of three steady full-field luminance exposures, yielding an individual calibration curve (participants 1–5: 67.0 / 267.1 / 531.2 scot cd·m⁻²; participants 5–25: 18.8 / 267.1 / 531.2 scot cd·m⁻²; participant 5 all four luminance levels).^21^ These luminance levels were chosen to achieve nominal rhodopsin bleach equivalents of 3.0%, 10.0%, 32.2% and 50.3%, calculated by using first-order (Alpern – Rushton) kinetics and assuming an 8 mm pupil diameter. ^22–25^ The lowest luminance level was reduced from 67.0 to 18.8 scot cd·m⁻² after the first five participants to maximize the span of the calibration curve.

Following the three full-field test runs, all participants were then tested after a flash bleach delivered by a confocal line-scanning ophthalmoscope (EIDON; composed of two LEDs with peaks at 459 nm and 520 nm) with dilated pupils, and a subset returned on a separate day for the same flash bleach without dilation. At the end of each study visit, pupil diameter was measured under photopic conditions using the MonCvONE device (Metrovision, Pérenchies, France) and was used to adjust for pupil size in all subsequent analyses. Photopic measurements were chosen over scotopic or mesopic, as they provided the highest image quality and most reliable pupil detection that showed the largest diameter on average. The overall study design and workflow are summarized in Figure 1.

**Figure 1.**
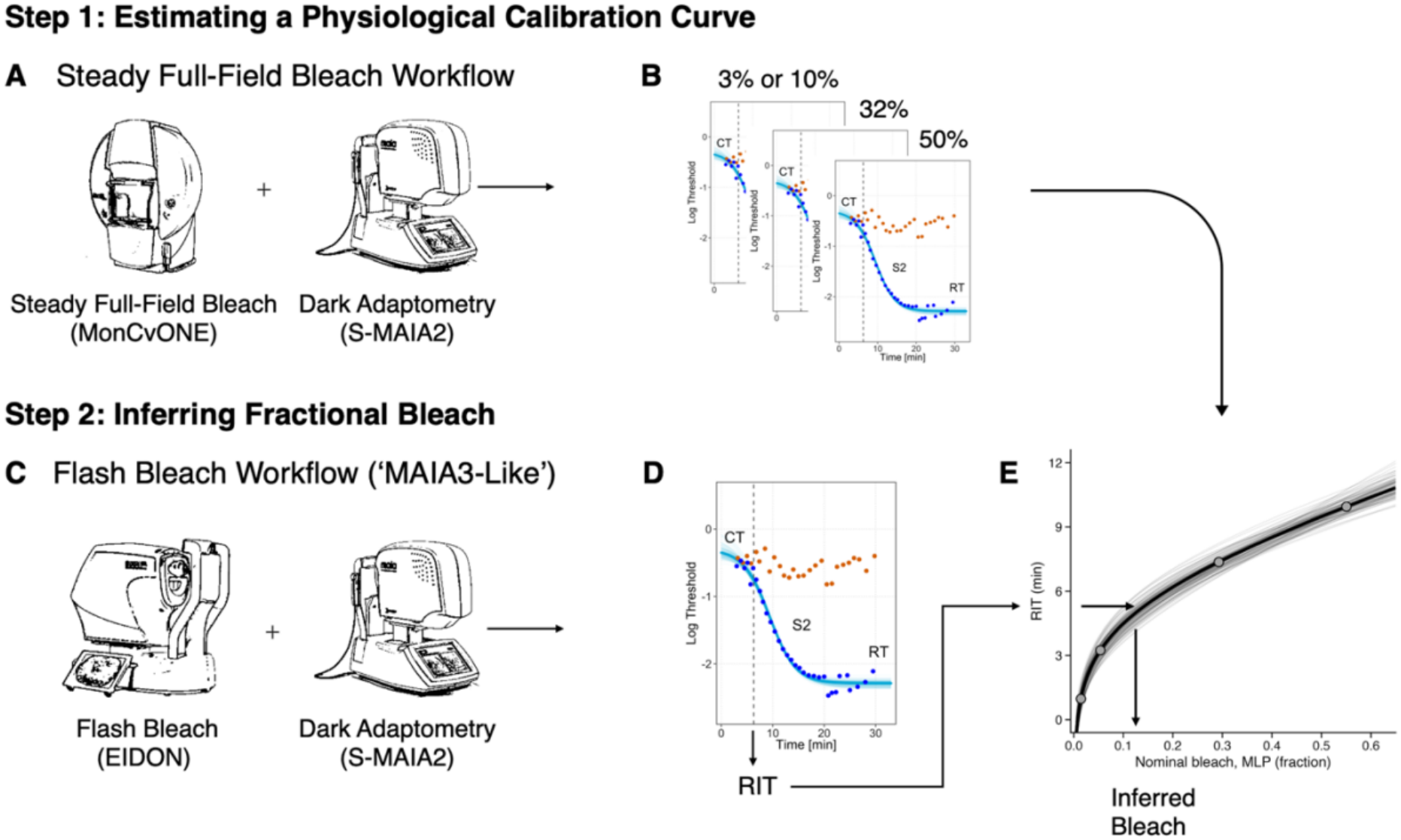
Experimental Design. The figure shows the experimental design and workflow of the different dark adaptometry techniques. First (panels A and B), calibrated steady full-field bleaches were used in conjunction with fundus-tracked dark adaptometry to obtain a physiological calibration curve for the whole cohort and each participant (mixed model, panel E). Second (panels C and D), participants underwent dark adaptometry following a scanning laser ophthalmoscopy-based flash bleach. The resulting rod intercept time was then used to infer the steady bleach equivalent of the flash bleach (panel E).

Steady full-field luminance was delivered as Ganzfeld exposures for 600 s at four scotopic luminances (18.8, 67.0, 267.1 and 531.2 scot cd·m⁻²) using the MonCvONE device (Metrovision, Pérenchies, France). Retinal illuminance was taken as the product of scotopic luminance and individual pupil area. Nominal bleach fractions were computed from the rate-limited (Mahroo – Lamb – Pugh) model, in which regeneration follows Michaelis – Menten kinetics with a saturating ceiling. We assumed a photosensitivity (bleaching) constant *Qₑ* = 1 × 10⁷ scot td·s together with the human rod parameters *Kₘ* = 0.20 and *v* = 0.085 min⁻¹ (*V_max = v(1 + K_m) =* 0.102 min⁻¹).^26,27^ With the individually measured pupil diameters, the four exposures correspond to median nominal bleaches of 1.4%, 5.4%, 29.3% and 55.0% (Table 2). For comparison, the same exposures were re-evaluated under the older first-order kinetics (Alpern–Rushton) model (Table 2, Supplementary Figure S1). ^22–25^ Supplementary Figure S1 shows the equilibrium bleach as a function of scotopic luminance under both models, and the sensitivity of the estimates to the exposure settings (variation in duration or pupil size).

**Table 1.** Cohort Characteristics.

|  | Participants<br>(n=25) |
|---|---|
| Age [years] |  |
| Median [IQR] | 27.3 [26.1, 28.6] |
| Sex |  |
| Female | 12 (48%) |
| Male | 13 (52%) |
| Study eye |  |
| Right | 12 (48%) |
| Left | 13 (52%) |
| Study eye visual acuity [logMAR] |  |
| Median [IQR] | -0.25 [-0.38, -0.14] |
| Study eye contrast sensitivity function |  |
| Area under the log contrast sensitivity function, median [IQR] | 1.52 [1.42, 1.63] |
| CSF Acuity (cpd)<br>Median [IQR] | 31 [26.6, 32.5] |

*cpd = cycles per degree*

**Table 2.** Steady exposures: median [range] across participants.

| **Luminance (scot cd/m2)** | **n** | **Retinal illuminance (scot td)** | **Exposure (log10 scot td s)** | **Nominal bleach, MLP** | **Nominal bleach, A-R** |
|---|---|---|---|---|---|
| 18.8 | 21 | 1170 [853, 1418] | 5.85 [5.71, 5.93] | 0.014 [0.010, 0.018] | 0.036 [0.027, 0.044] |
| 67.0 | 5 | 3892 [2881, 4849] | 6.37 [6.24, 6.46] | 0.054 [0.038, 0.069] | 0.114 [0.086, 0.139] |
| 267.1 | 25 | 16245 [11487, 20146] | 6.99 [6.84, 7.08] | 0.293 [0.196, 0.367] | 0.369 [0.286, 0.426] |
| 531.2 | 25 | 32308 [22846, 40068] | 7.29 [7.14, 7.38] | 0.550 [0.414, 0.632] | 0.556 [0.460, 0.614] |

Each dark adaptometry measurement was conducted using the previously developed protocol for the S-MAIA2 (iCare/CenterVue, Padova, Italy) device, thoroughly described in the work of Oertli et al.^15^. After the setup of the S-MAIA2 device via the Open Perimetry Interface (OPI), a scanning laser ophthalmoscopy image was performed, which is used to provide the fundus tracking through the whole examination. The device presented cyan and red Goldmann III-sized stimuli (peak wavelengths of 505 nm and 627 nm, duration of 200 ms) along the temporal horizontal meridian at 2°, 4° and 6° from the fovea (temporal retina, nasal visual field) using the pre-set “5-up-1-down staircase” strategy: At each test locus, the first stimulus was presented at an intensity 5 dB dimmer than the last stimulus seen at this locus. If the stimulus was seen, the intensity was further reduced by 5 dB. If the stimulus was not seen, the intensity was increased in 1 dB steps until the participant responded. The next locus was then tested in the same manner. Each test lasted 20 minutes or longer if seen necessary by the investigator. After every run, there was a short break of around 5 minutes, still in full darkness to provide rest and ensure full dark adaptation.

### Statistical Analysis

Analyses were performed in R, with Bayesian models fitted in brms/Stan (cmdstanr) using seeded, reproducible scripts (code and data on Zenodo). Descriptive data are reported as median [interquartile range, IQR], and model summaries as posterior median [95% credible interval, CrI].

### Dark Adaptation Curve Fitting

The biphasic dark-adaptation model was fitted separately to each exam and eccentricity (354 fits), with a Gaussian likelihood on log threshold *θ*(t):

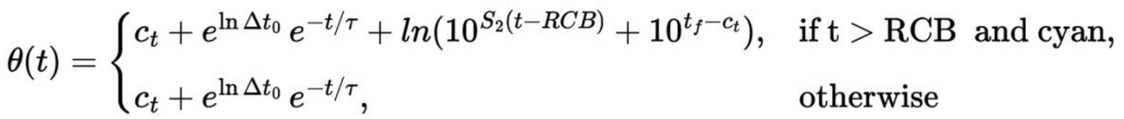

The parameters denote:

• *c_t_* – dark-adapted cone threshold (log units),

• *t₀* — initial threshold at t=0 (log units),

• *τ* — cone time constant (min),

• *RCB* — rod–cone break (min),

• *S₂* — rod-phase slope (log units/min),

• *t_f_* — final rod threshold (log units).

Priors were weakly informative and bounded. Four chains × 4,000 iterations (1,000 warm-up) were run per fit; 351 of 354 reached R̂ < 1.01 without divergent transitions. Rod intercept time (min) was derived per posterior draw as the first crossing of the -1.4 log unit criterion.

### Calibration and Inversion

Rod intercept time (RIT) was regressed on fractional bleach *B* as

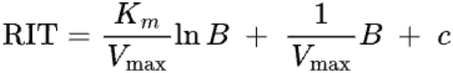

with a Student-t likelihood; the coefficients a = K_m/V_max, b = 1/V_max and c were estimated separately for each eccentricity, with random intercepts for participant and for participant by eccentricity; B was each participant’s nominal rate-limited bleach. This formula was derived from equation 9 in Lamb and Pugh (2004), or equation A6 of Mahroo and Lamb (2004).^28,29^

The model was fitted to historical data for validation (cf. Supplementary Figures S2 and S3), as well as to the current steady full-field luminance data to obtain the calibration curves.^28,30,31^ Equivalent steady full-field luminance of the flash bleach was obtained per posterior draw by grid inversion of this relationship at each locus’s rod intercept time, conditioning on that subject’s and that eccentricity’s intercept.

Dilation was compared within the 17 participants measured both ways, as the median within-subject difference and ratio per draw, with the posterior probability of direction.

Cross-validated prediction error. As the protocol contained no 1:1 replicate, each of the 118 exams was held out in turn, a factor model (parameter ∼ luminance + eccentricity + (1 | subject), with eccentricity-specific residual scale) refitted, and the held-out values predicted. We report bias and the 95% observed-minus-predicted range.

## RESULTS

### Cohort Characteristics

A cohort of 25 healthy volunteers (13 male, 12 female), with a median [IQR] age of 27.3 years [26.1, 28.6], was included in the study (Table 1). The median visual acuity of the study eye was -0.25 [-0.38, -0.14] logMAR and the median area under the log contrast sensitivity function was 1.52 [1.42, 1.63], which confirms good visual function in the entire cohort. In addition, all participants showed regular findings on slit-lamp examination and SD-OCT.

### Dark Adaptation Curve Characteristics

All 25 participants underwent dark adaptometry after each of three steady full-field luminance exposures, and were then tested after a flash bleach delivered by a confocal line-scanning ophthalmoscope (EIDON) with dilated pupils. 17 returned on a separate day for the same flash bleach without dilation. Representative dark adaptation curves for all six bleaching conditions in a single participant are shown in Figure 2.

**Figure 2.**
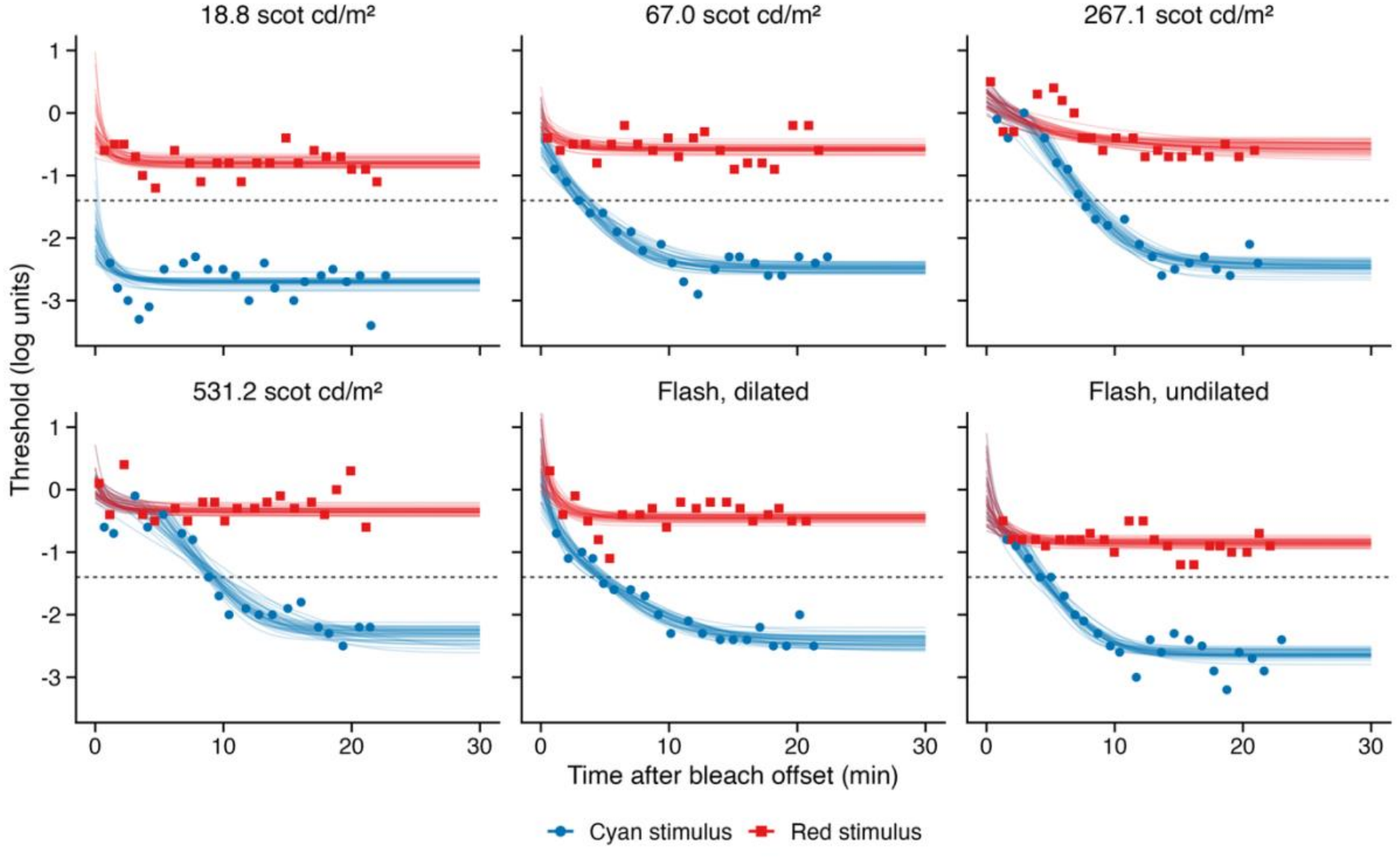
Participant Example with Estimated Dark Adaptation Curves. The figure shows all 6 different dark adaptation modalities tested in the study. The *x-axis* shows the time in minutes after the bleach ended. The *y-axis* shows the lowest stimulus intensity the participant could perceive in log units. The red stimuli display the cone sensitivity, while the blue stimuli display the rod sensitivity. This figure shows data from a single observer as an example. For this observer, the cone and rod thresholds appear to vary with bleach strength; however, we did not observe this as a general trend across the dataset (Supplementary Figure S5).

The cone threshold and final rod threshold as steady-state parameters were similar across nearly all bleaching conditions, except the measurement of the undilated flash bleach, in which thresholds were 0.13 -0.21 log units lower (Supplementary Table S1, Supplementary Figure S5). All measurements followed photoreceptor topography: for the 531.2 scot cd·m⁻² steady luminance, cone threshold decreased toward the fovea (-0.82 [-0.85, -0.78] log units at 2° versus -0.55 [-0.59, -0.51] at 6°) while rod threshold decreased with eccentricity (-2.13 [-2.20, -2.05] log units at 2° versus -2.41 [-2.46, -2.36] log units at 6°). Since the S2 slope became steeper with eccentricity (-0.152 [-0.181, -0.124] log units/min at 2° to -0.201 [-0.223, -0.180] log units/min at 6° at 531.2 scot cd·m⁻²), a locus-specific calibration was chosen.

As expected, the dynamic parameters varied systematically with bleach (Supplementary Table S1, Supplementary Figure S5). Rod intercept time at 2° rose from 2.46 [2.14, 2.82] min at 18.8 scot cd·m⁻² to 11.39 [10.75, 12.06] min at 531.2 scot cd·m⁻², and rod-cone break time shifted from negative values at the lowest bleaches (rod-mediated thresholds from the first measurable time point, without a resolvable cone plateau) to 6.51 [5.61, 7.42] min at 531.2 scot cd·m⁻². For the 531.2 scot cd·m⁻² steady bleach, rod intercept times (9.59 to 11.39 min) and rod-cone break times (5.03 to 6.51 min) across 2° to 6° were comparable to values previously reported for a similar retinal exposure.^15^

### Inferred Flash Bleach Intensity

Across loci, rod intercept time rose steeply at low nominal bleach fractions and then entered a (mostly) linear phase of constant slope, following the same form as the relationship reported by Cideciyan et al., Dimitrov et al. and Lamb et al. (Supplementary Figure S3).^28,30,31^

This relationship allowed a Lamb-Pugh calibration curve of rod intercept time versus bleach fraction fitted at each locus to the graded steady bleaches to infer the flash bleach strength (Figure 3A). The measured rod intercept times at 2°, 4° and 6° (posterior median [95% CrI]) of 5.63 min [5.16, 6.16], 5.02 min [4.68, 5.38], 5.38 min [5.09, 5.64] yielded a steady bleach equivalent that increased with eccentricity: 7.0% [4.4, 10.7], 11.1% [8.3, 14.4] and 14.8% [11.4, 18.8] at 2°, 4° and 6° with pupil dilation (Supplementary Table S1, Table 3).

**Figure 3.**
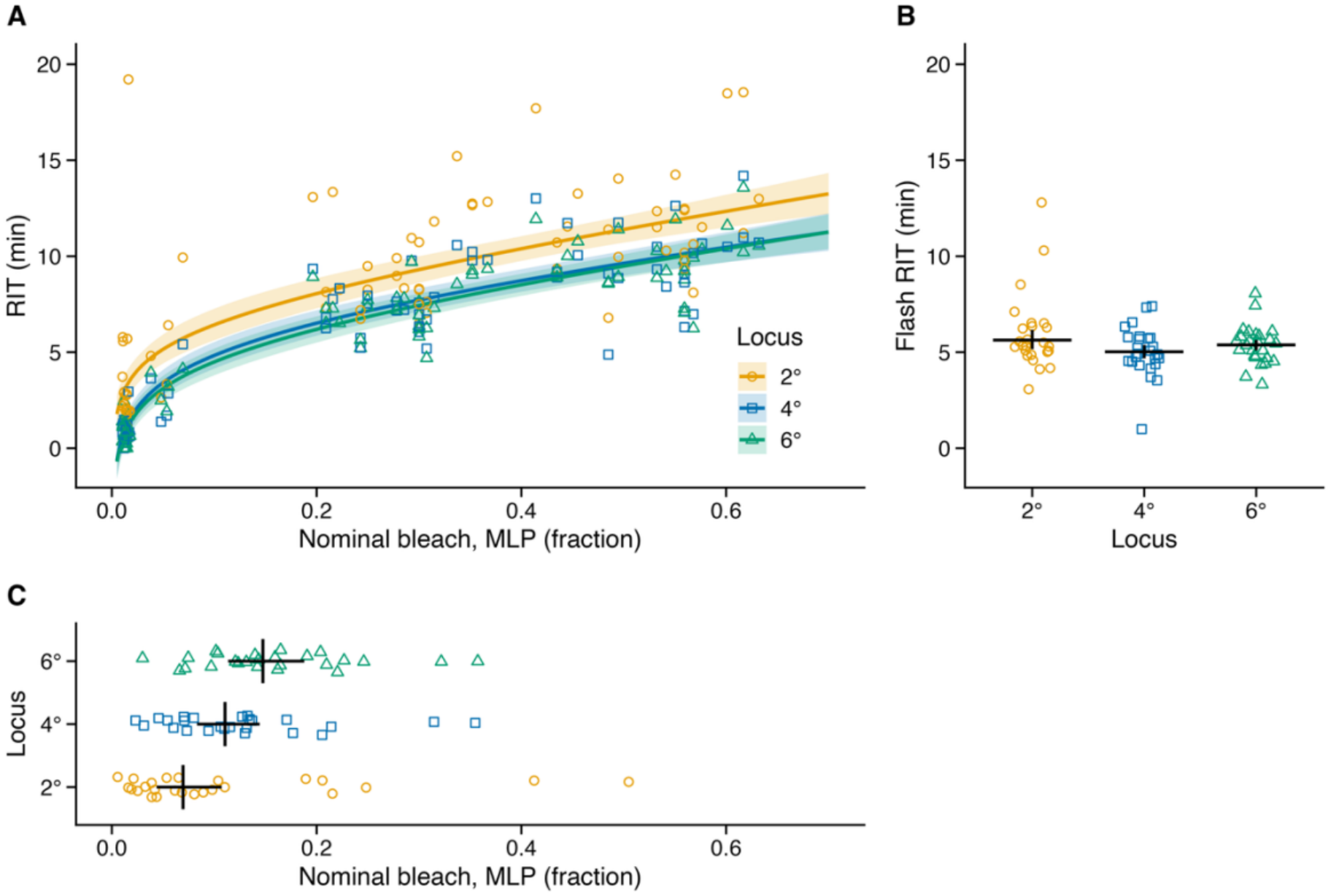
Lamb – Pugh Calibration of our Data, stratified by Eccentricity. Panel A shows the Lamb-Pugh Calibration divided into the three eccentricities from the fovea (2° = yellow, 4° = blue, 6° = green). The nominal bleach is on the x-axis, and the rod intercept time is on the y-axis; it shows the anticipated biphasic pattern. Panel B shows the rod intercept times for the flash bleach with dilated pupils. As before, the 2° stimulus shows a slower, more variable adaptation compared to the other two. Panel C shows the inferred nominal bleach for the flash bleach. The outlier at 2° is likely explained by a relatively large rod-free zone in the center, including 2° eccentricity.

**Table 3.** 600-s steady exposure equivalent to the flash: posterior median [95% CrI] of the cohort median (median pupil 8.8 mm)

| **Condition** | **Locus** | **n** | **Equivalent retinal illuminance (scot td)** | **Luminance at median pupil (scot cd/m2)** | **Nominal bleach, MLP** | **Outside calibrated range (n)** |
|---|---|---|---|---|---|---|
| Flash (dilated) | 2° | 25 | 4864 [3258, 6982] | 80 [54, 115] | 0.070 [0.044, 0.107] | 1 |
| Flash (dilated) | 4° | 25 | 7159 [5657, 8913] | 118 [93, 147] | 0.111 [0.083, 0.144] | 0 |
| Flash (dilated) | 6° | 25 | 9071 [7321, 11077] | 149 [120, 182] | 0.148 [0.114, 0.188] | 0 |
| Flash (undilated) | 2° | 17 | 2329 [1443, 3698] | 38 [24, 61] | 0.030 [0.018, 0.051] | 3 |
| Flash (undilated) | 4° | 17 | 5126 [3942, 6671] | 84 [65, 110] | 0.074 [0.054, 0.101] | 0 |
| Flash (undilated) | 6° | 17 | 6847 [5336, 8690] | 113 [88, 143] | 0.105 [0.078, 0.140] | 0 |

### Flash Bleach With and Without Pupil Dilation

In the subjects examined under both conditions, the steady full-field luminance equivalent of the flash was consistently lower without dilation (Figure 4; Supplementary Table S2). Within-subject contrasts were negative at every eccentricity (-0.88 [-1.61, -0.08], -0.63 [-1.10, -0.17] and -0.82 [-1.30, -0.37] RIT difference undilated -dilated in min at 2°, 4° and 6°), with P(ratio < 1) of ≥0.9845. Expressed as a ratio, the undilated flash delivered 0.64 [0.42, 0.96] of the dilated equivalent at 2° and 0.78 [0.65, 0.94] and 0.75 [0.61, 0.88] at 4° and 6°, i.e., an apparent loss of roughly one fifth to one third of the effective bleach. The bias regarding rod intercept time – the clinical parameter of interest – was small (Supplementary Table S2).

**Figure 4.**
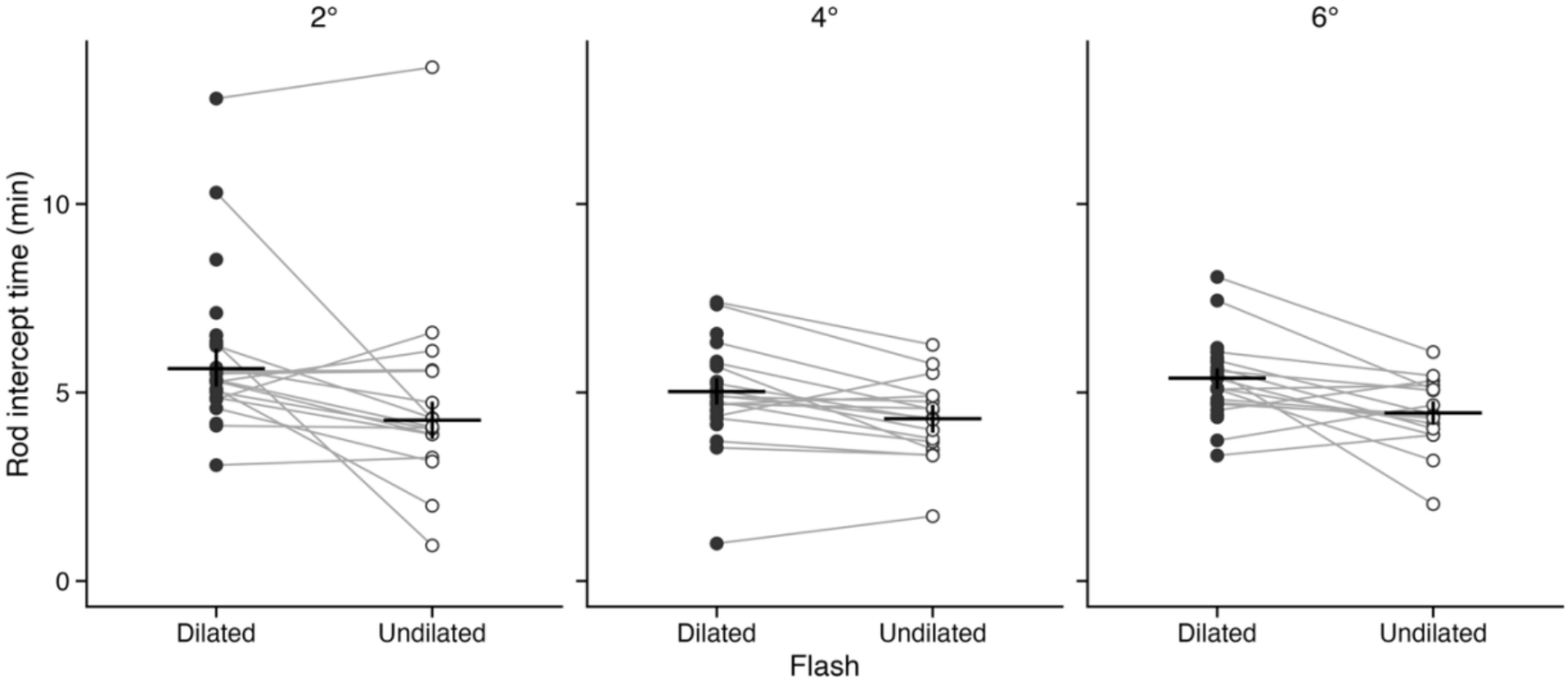
EIDON Bleach dilated vs. non-dilated. The three panels show the rod intercept time after the flash at the 3 different eccentricities. *Black* indicates dilated and *white* non-dilated examinations. Individual measurements are shown as *dots*, with the *bar* representing the group median. Measurements from the same participant are connected by *grey lines*. While the dilated exams show a slightly longer rod intercept time, the non-dilated exams show less variability between participants.

### Test-Retest Reliability

Although the protocol contained no 1:1 replicate, the repeated-measures design allowed prediction error to be quantified by leave-one-exam-out cross-validation of the bleach- and eccentricity-dependent model (118 exams per locus). Residuals were unbiased (|bias| < 0.005 for all parameters) and mostly homoscedastic across the predicted range at all eccentricities (Supplementary Figure S6; Supplementary Table S3). The deduced 95% repeatability coefficients for rod intercept time decreased with eccentricity (7.13, 3.69 and 3.23 min at 2°, 4° and 6°). In contrast, deduced 95% repeatability for rod-cone break time (6.57 to 5.46 min), S2 slope (0.157 to 0.143 log units/min) and cone threshold (0.34 to 0.36 log units) were largely eccentricity-independent. Rod threshold was least repeatable at 2° (0.42 log units) and comparable at 4° and 6° (0.31 and 0.31 log units).

## DISCUSSION

Among established visual function tests, dark adaptometry has the strongest evidence base for separating and stratifying the early stages of AMD, is prognostic for incident disease, and exhibits considerable progression over follow-up periods relevant to clinical trials, making it a highly attractive outcome measure for trials of new therapies for early AMD.^12,19,32–34^ Importantly, this clinically relevant signal is spatially confined: rod dysfunction is maximal in the parafovea, with abnormal rod intercept times in 86% of early/intermediate AMD eyes at 2° eccentricity, and becomes progressively less pronounced towards the mid-macula (69% at 4° and 60% at 6°), underscoring the need for spatially precise, fundus-controlled testing.^13,19,25,35,36^

To date, no instrument combines a fully automated workflow, an integrated rhodopsin bleach, and scanning laser ophthalmoscopy-based fundus tracking. Such an integrated workflow is a prerequisite for large multicenter therapeutic trials, in which a uniform and comparable dark-adaptometry protocol is essential. The recently introduced MAIA3 device offers a scanning laser ophthalmoscope for color fundus photography and therefore enables such a single-device workflow for fundus-controlled dark adaptometry.^20^ Because the MAIA3 was not yet available at the time of this study, we used the EIDON line-scanning ophthalmoscope as a surrogate bleaching source; the flash source used in EIDON is identical to that of MAIA3, according to manufacturer specifications, so the delivered bleach is equivalent.

Our steady full-field luminance data, together with three historical datasets obtained with calibrated nominal bleaches (Cideciyan et al., Dimitrov et al., and Lamb et al.), showed the anticipated logarithmic–linear dependence of rod intercept time on fractional bleach: a steep initial rise, followed by an approximately linear increase for nominal bleaches above 15% (Figure 3, Supplementary Figure S3).^28,30,31^ For these calculations, the rate-limited Mahroo – Lamb – Pugh (MLP) model was chosen over the traditional Alpern – Rushton kinetics, as the MLP model captures the nearly linear increase in RIT after higher nominal bleach intensities as well as the exponential RIT-increase after lower intensities. This allows a direct comparison of RIT kinetics across bleach intensities.

The inferred steady full-field luminance equivalent of the flash bleach was 11.1% and 14.8% at 4° and 6° eccentricity, and thus at the transition zone of the steep segment of this relationship. Weaker fractional bleaches have been reported to yield atypical dark-adaptation curve shapes.^31^

Rod intercept times agreed closely with predictions from the steady full-field calibration at 4° and 6°, but were markedly shorter at 2° (Figure 3), indicating a smaller effective bleach at the more central locus. The spectral composition of the flash provides a likely basis for this difference (two LEDs with peaks at 459 nm and 520 nm). Its 459-nm component is near the peak absorption of macular pigment, whereas the 520-nm component is minimally affected.^37^ With macular pigment optical density of 0.1–0.2 at 2°, only approximately 63-79% of the 459-nm light would be transmitted to the photoreceptors.^38,39^ Because macular pigment density falls rapidly with eccentricity, comparable attenuation would not be expected at 4° or 6°. Selective filtering of the short-wavelength LED component therefore offers a physiologically coherent explanation for the reduced flash bleach equivalent and accelerated apparent dark adaptation at 2°.

The reasonable agreement between dilated and nondilated flash bleach equivalents supports the feasibility of a nondilated dark adaptation workflow. This is expected because retinal irradiance is approximately independent of pupil diameter when the optical system limits the effective entrance aperture. Although the nondilated bleach is somewhat lower (75% at 4° and 6°), the resulting changes in rod intercept time are low (bias of -1.5 minutes). In contrast, AMD-related abnormalities in rod-mediated recovery commonly exceed 10 minutes. The small magnitude of the pupil-related effect therefore supports use of the method in broader, screening-relevant settings where dilation would reduce practicality.

Finally, the repeated-measures design provided otherwise scarce reliability estimates for dark adaptometry in general.^40–42^ At 4° and 6°, visit-to-visit changes or deviations from the norm in rod intercept time exceeding approximately 4 minutes are likely to exceed measurement variability and may represent a clinically meaningful difference for early AMD screening or intervention studies. Based on the current data and the previously published data, the test-retest reliability of fundus-controlled dark adaptometry appears likely better than that reported for free-viewing dark adaptometry; however, a direct head-to-head comparison is lacking.^15,40–42^

### Limitations

This study is based on healthy volunteers given the burden of repeated dark adaptometry testing. Test-retest reliability estimates may be optimistic. We used the EIDON line-scanning ophthalmoscope for the bleach as a surrogate since the MAIA3 was not available at the time of the study, but the light exposure to the retina is according to the manufacturer identical for both devices. In addition, the current workflow necessitates a rapid switch from the EIDON to the S-MAIA2 device, resulting in a data loss during the switching period (typically 3 – 5 s), which is accounted for in the data analysis. This limitation should be overcome in the future by using the MAIA3 as a single device for the bleach and the measurement. Due to the test settings of the S-MAIA2 device, the expected cone-plateau-to-final-rod-threshold difference is lower than in the previous work of Pugh et al. (Supplementary Note S1 and Supplementary Figure S4).^23^ Consequently, in our test settings, the S2 slope extends over a shorter time interval, which makes determining the rod intercept time more challenging, though still feasible. Although pupil diameter was accounted for in the analysis, it was measured at the end of the visit rather than during the bleaching exposure. In contrast to the approach of Pugh et al., uniform regeneration kinetics were assumed for all participants.^23^ Determining an individual Vmax for every participant would likely have further increased measurement precision. However, given the already extensive testing protocol, this was not feasible within the present study and could be considered in future work. Finally, the study visit was split in half (four dilated exams at one visit and one nondilated exam at the other (n=17)). Although this design was chosen to improve participant comfort, it may have introduced some bias.

In conclusion, we successfully implemented a flash bleach in the fully automated fundus-controlled dark adaptometry workflow. This bleach method shortens the examination and might remove the need for mydriatic eye drops in the future. Our long-term goal is a single-device workflow; this study takes the first step by confirming feasible device settings. Single-device fundus-controlled dark adaptometry could then assess and monitor localized rod-function changes in large clinical trials for AMD and other macular diseases.

## Data Availability

All data produced will be made publicly available on Zenodo upon publication.

## COMMERCIAL RELATIONSHIPS DISCLOSURES

|  |  |
|---|---|
| Theresa Lipsky: | None (N) |
| Georg Ansari: | BrightFocus Foundation (R), iCare (R), F. Hoffmann-La Roche (R) |
| Alberto Rosso: | iCare (E) |
| Chiara Rui: | iCare (E) |
| Silvia Gazzina: | iCare (E) |
| Ville-Pekka Seppä: | iCare (E) |
| Nicolas Feltgen: | AbbVie (C), Bayer (C), Chiesi (C), Heidelberg Engineering (C), Novartis (C), Apellis (C), F. Hoffmann-La Roche (C) |
| Kristina Pfau: | Daiichi Sankyo (C), Bayer (R), Heidelberg Engineering (R), F. Hoffmann-La Roche (R) |
| Maximilian Pfau: | F. Hoffmann-La Roche (E), Novartis (R), Apellis (C, F), iCare (F) |

