## Supplementary material for "Confocal Flash Bleaching for Fundus-Controlled Dark Adaptometry: A Prospective Bleach-Calibration Study in Healthy Eyes": Online Supplement

#### Supplementary Note S1. Expected cone-plateau–to–final-rod-threshold difference with the S-MAIA

Pugh (1975) reported a rod range of ~3.4–3.6 log units between the cone plateau and the final rod threshold; we observed ~1.9 log units.[1] Because both thresholds are measured with the same stimulus within each respective experimental set-up, this difference is independent of photometric units (10 dB = 1 log unit) but depends on the stimulus conditions.

- **Wavelength.** Pugh‘s test light (Wratten 47B, dominant scotopic wavelength 450 nm, or a 460 nm interference filter) favors rods over L+M cones by 0.51–0.55 log units, the S-MAIA cyan LED (peak 505 nm) by only 0.20 log units (Supplementary Figure S4A).[2,3] This accounts for 0.31–0.35 log units. However, at 450–460 nm, S-cones are spectrally favored over L+M cones may have contributed to Pugh's cone plateau. Macular pigment filters the narrow-band stimulus similarly for rods and cones.[4]
- **Photoreceptor topography.** The rod:cone ratio is ~1.8, 4.8 and 7.9 at 2°, 4° and 6°, versus ~19 at Pugh‘s 13.4° (Supplementary Figure S4B).[5] Lower rod density (0.19 and 0.11 log units at 4° and 6°; up to 0.39 and 0.22 if sensitivity scales with density squared) and higher cone sensitivity near fixation (0.27 and 0.20 log units; based on normative perimetry data) both reduce the difference.[6,7]
- **Further contributors with limited data.** Dark-adapted rods summate over ~1–3°, so the Goldmann III stimulus (0.43°) falls below the rod but above the cone Ricco area.[8–12] Relative to Pugh's 1.9° target, this costs rods an estimated 0.57 log units (range 0.27–0.65); however, scotopic summation has not been measured at 2–6°.[13,14] The contribution of the S-MAIA infrared tracking light could not be quantified since stimulus presentation is only possible while the scanning laser ophthalmoscope is running.

Together, these factors predict ~2.1 log units at 4° (range 1.5–2.8) and ~2.2 log units at 6° (1.7–2.9), consistent with the observed ~1.9 log units.

**Supplementary Figure S1. Predicted rhodopsin bleach produced by the steady full-field bleaching exposures, and its dependence on exposure duration and pupil diameter.**

(**A**) Equilibrium (steady-state) bleach fraction as a function of retinal illuminance. Colored vertical lines mark the four study luminances at the median pupil diameter. (**B**) Bleach as a function of exposure duration, color-coded by scotopic luminance as in (A). The vertical line marks the 600 s (10 minute) exposure used in this study, by which time the exposures had reached 78% – 97% (first-order) and 86% – 99% (rate-limited) of their equilibrium bleach. (**C**) Bleach as a function of pupil diameter for a 600 s exposure, color-coded as in (B). The grey bar marks the range of the dilated photopic pupil diameter of all participants.

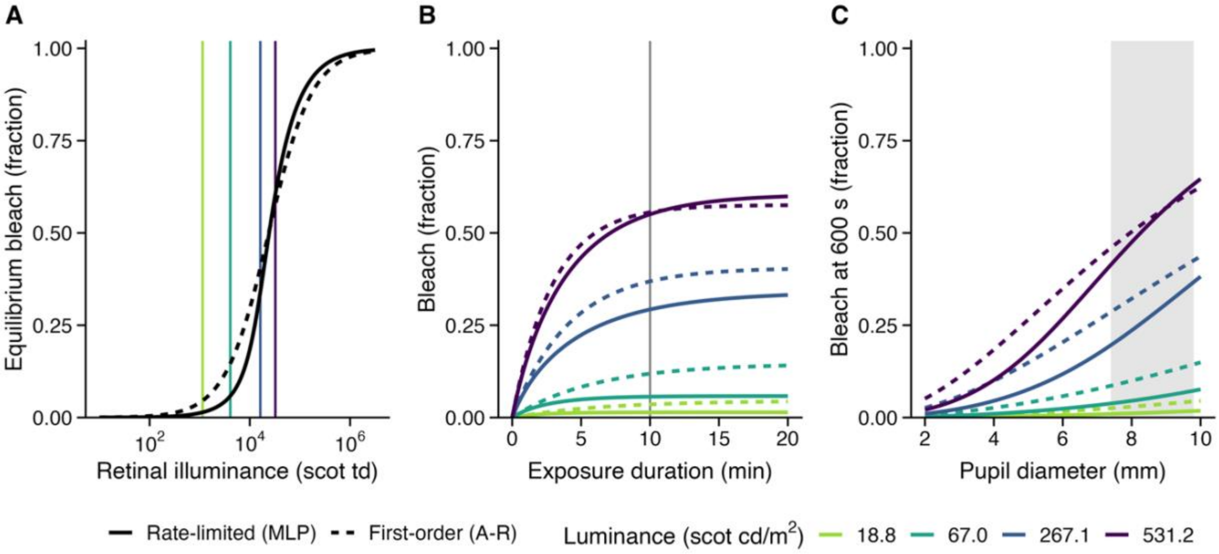

### Supplementary Figure S2. Relationship of Bleach Strength and Rod Intercept Time

(**A**) Decline of free opsin after bleaches of different size. Above $K_m$ (dotted line) opsin declines at a nearly constant rate; below it the decline is exponential. The rod intercept time is the time at which opsin reaches a fixed criterion level $B_c$ (dashed line). (**B**) Resulting rod intercept time as a function of bleach, with the logarithmic and linear terms shown separately. Curves are drawn for $K_m = 0.20$, $V_{max} = 0.102$ $min^{-1}$ and $B_c = 0.02$ for illustration; in the analysis the coefficients a, b and c were estimated from the data. (**C**) Rearrangement of the rate-limited regeneration model into the fitted calibration form.[15]

[15]

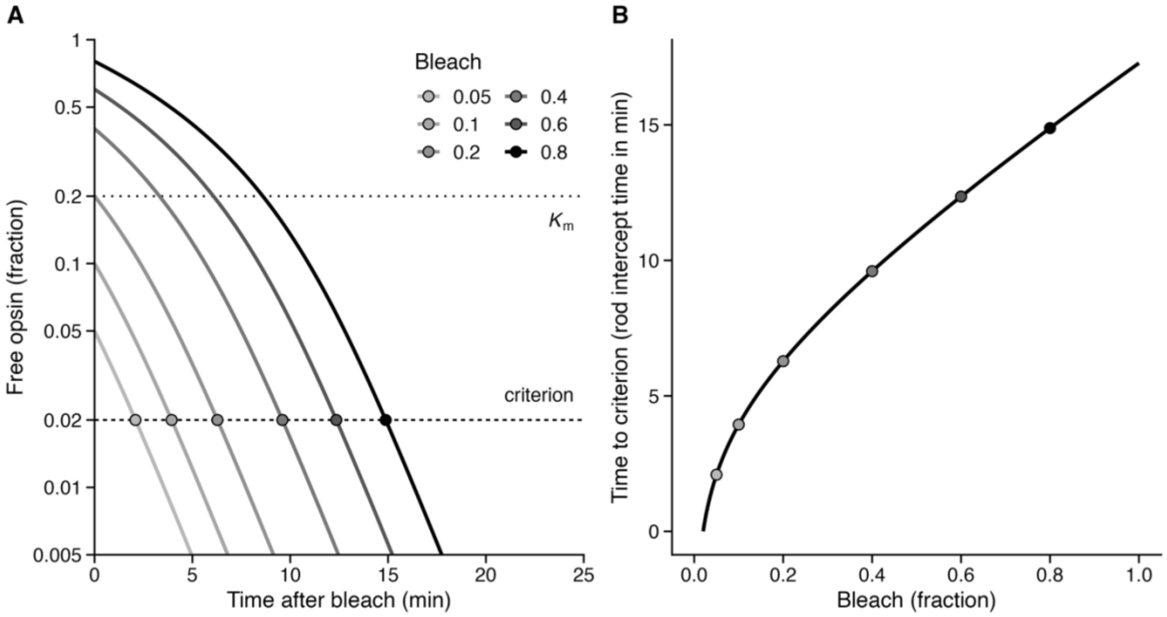


**C**

$$\frac{\mathrm{d}Ops}{\mathrm{d}t} = -\frac{V_{\max}\, Ops}{Ops + K_m}, Ops(0) = B \quad \rightarrow \quad t = \frac{K_m}{V_{\max}} \ln\left(\frac{B}{B_c}\right) + \frac{B - B_c}{V_{\max}} \quad \rightarrow \quad \mathrm{RIT} = a \ln(B) + bB + c$$

Rate-limited regeneration

Time to reach criterion

Fitted calibration model

$$a = \frac{K_m}{V_{\max}}, b = \frac{1}{V_{\max}}, c = -\frac{K_m \ln(B_c) + B_c}{V_{\max}}$$

### Supplementary Figure S3. Lamb-Pugh Calibration Curves

The formula from Lamb et al. was used to model dependency curves of historical data from Cideciyan et al., Dimitrov et al., and Lamb et al.[15–17] All datasets exhibited a biphasic pattern, characterized by an initial rapid increase in rod intercept time followed by a linear phase with a constant slope.

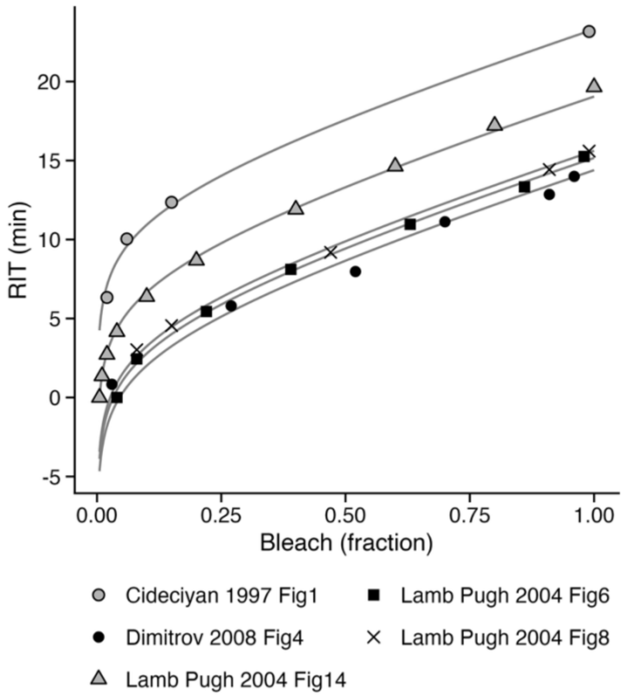

### Supplementary Fig. S4. Wavelength and photoreceptor topography.

(**A**) Top: test spectra of Pugh (1975; black: 460 nm interference filter, dashed: dominant scotopic wavelength of the Wratten 47B filter) and the S-MAIA cyan LED.[18] Bottom: rod (CIE $V'(\lambda)$) and L+M cone (CIE 2006 10° V_F, macular pigment removed) sensitivity; numbers give the rod–cone difference (log units) at 450 nm, 460 nm and for the cyan LED (spectrum-weighted, plotted at its 505 nm centroid). (**B**) Cone density (Curcio et al., 1990, mean of four meridians) and rod versus eccentricity (0.288 mm/deg); points mark the S-MAIA loci (2°, 4°, 6°) and Pugh's test location (13.4°).

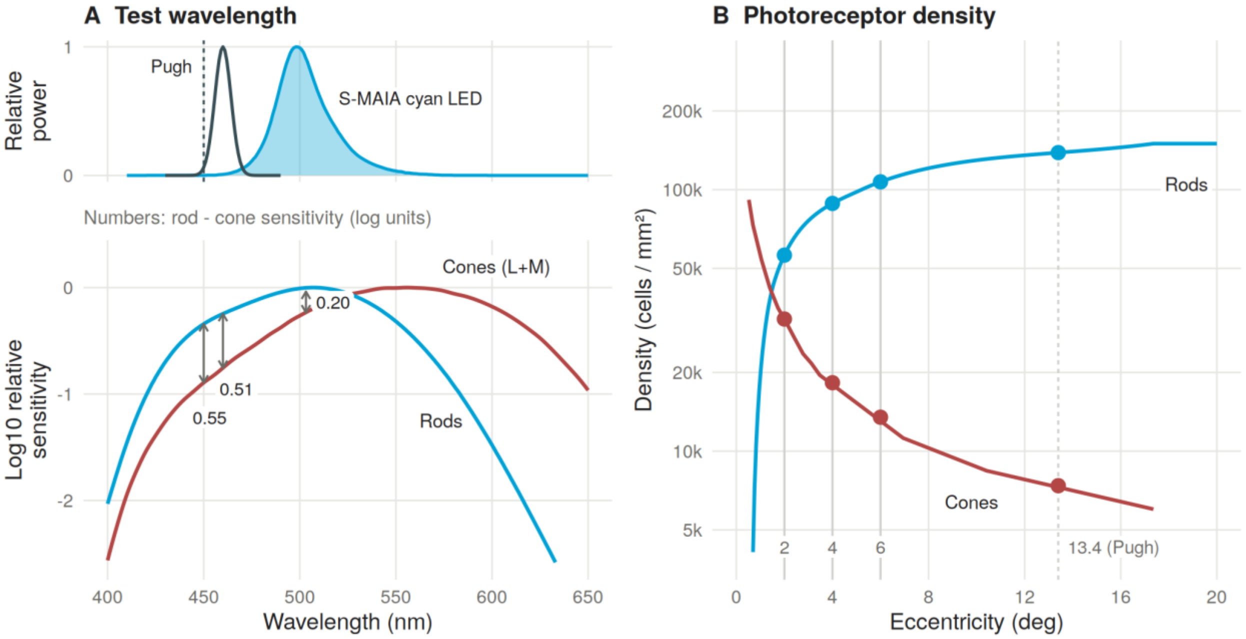

### Supplementary Figure S5. Ancillary Parameters across Bleach Conditions

To assess comparability and consistency of the different bleach modalities, not only the rod intercept time was calculated but several other ancillary parameters of the dark adaptation curve. The four panels display the rod-cone break time, the cone threshold, the rod threshold and the rod-phase slope (S2). All ancillary parameters showed consistency across bleaching modalities.

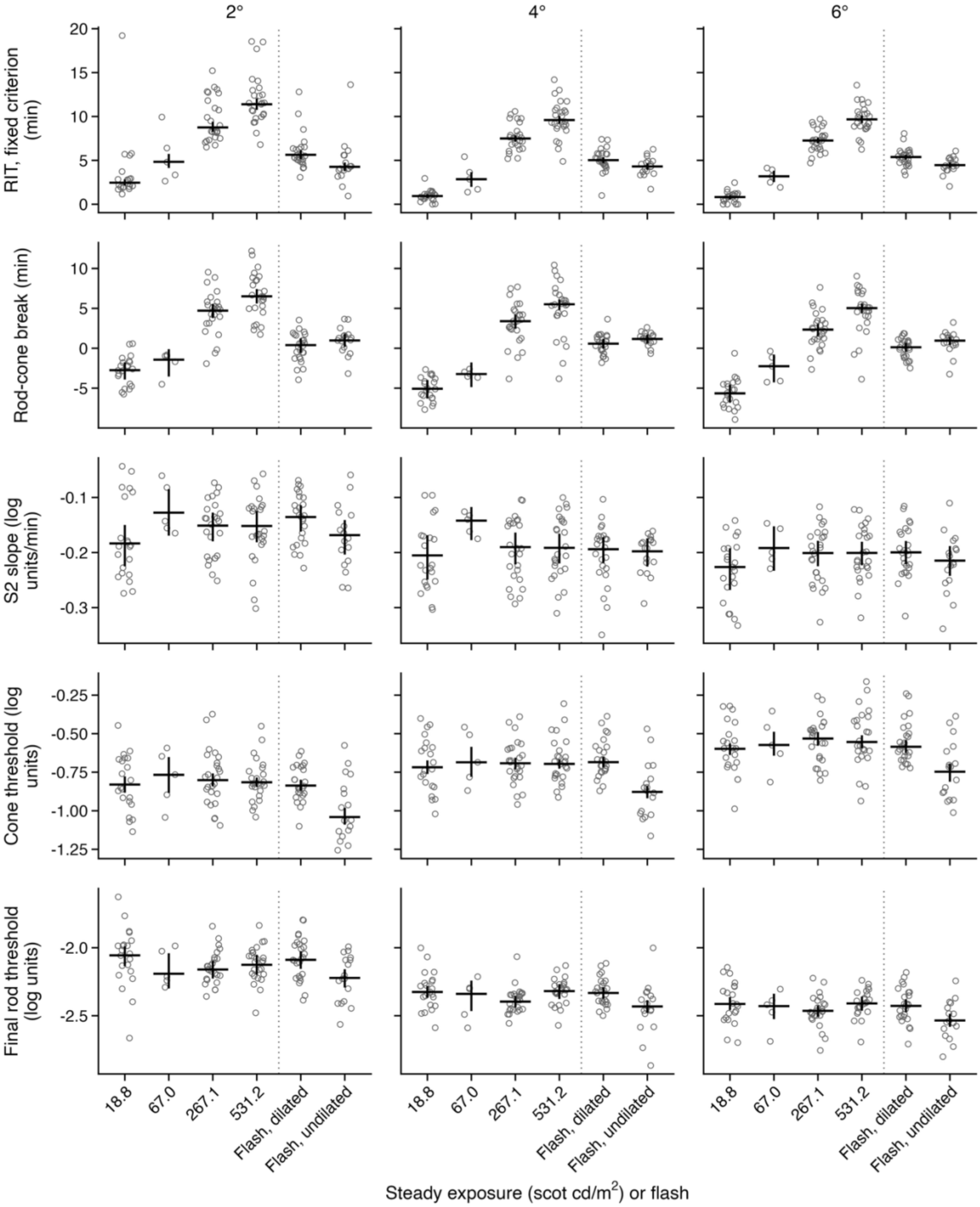

### Supplementary Figure S6. Bland-Altman: leave-one-exam-out cross validation

Each row shows one parameter and each column one eccentricity (2, 4 and 6 degrees), pooled across all bleaching modalities. Differences between predicted and observed values are plotted against their mean. The *central solid line* represents the mean bias; the *dashed lines* indicate the 95% limits of agreement. The slightly stronger variability at 2 degrees eccentricity is discussed to be caused by the variability of rod free zone diameter in each participant.

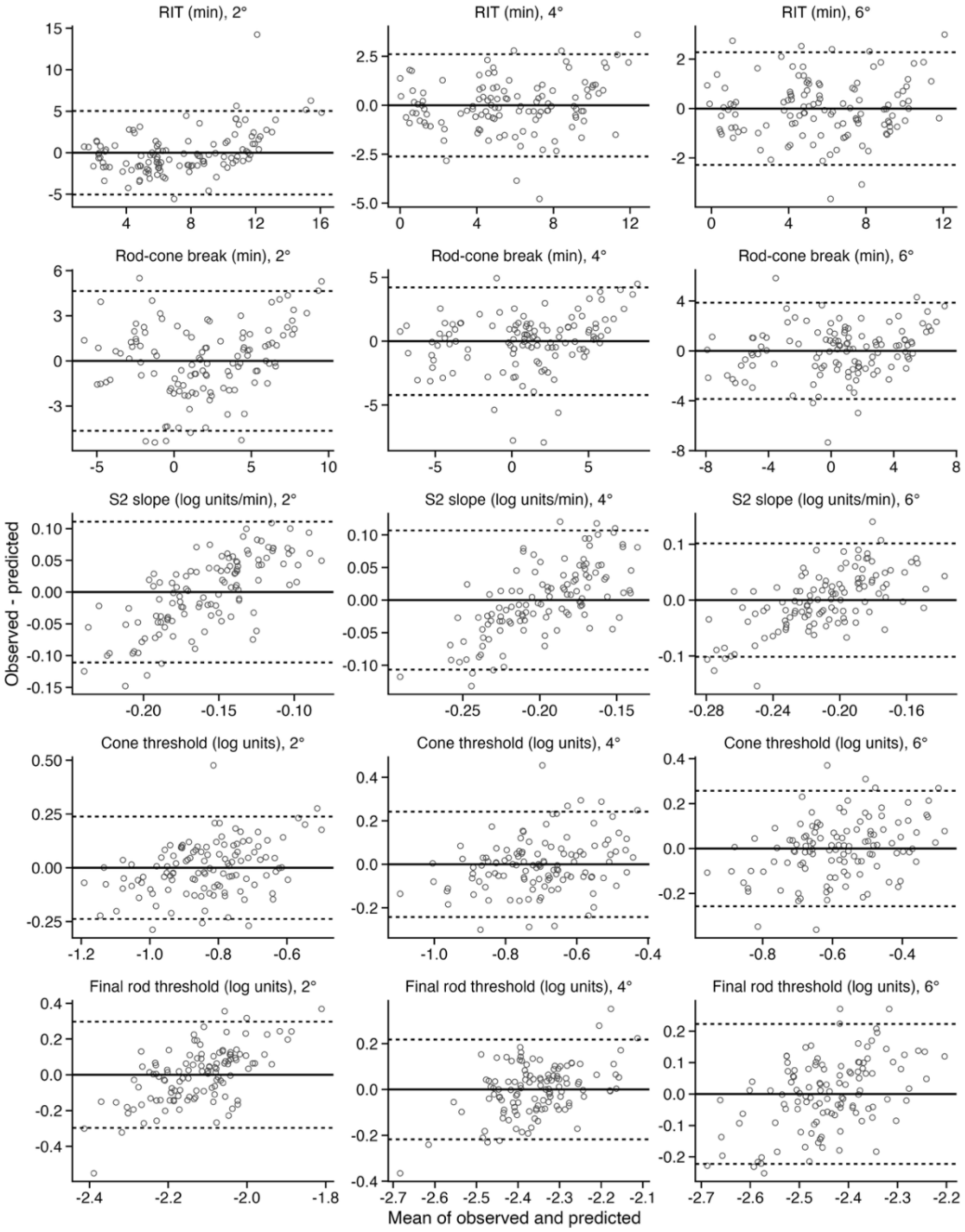

### Supplementary Table S1. Dark-adaptation parameters: posterior median [95% CrI] of the cohort median

| Parameter | Locus | 18.8 (n = 21) | 67.0 (n = 5) | 267.1 (n = 25) | 531.2 (n = 25) | Flash (dilated) (n = 25) | Flash (undilated) (n = 17) |
| --- | --- | --- | --- | --- | --- | --- | --- |
| RIT, fixed criterion (min) | 2° | 2.46 [2.14, 2.82] | 4.83 [4.13, 5.73] | 8.75 [8.24, 9.41] | 11.39 [10.75, 12.06] | 5.63 [5.16, 6.16] | 4.26 [3.77, 4.76] |
| RIT, fixed criterion (min) | 4° | 0.94 [0.72, 1.14] | 2.85 [1.98, 3.66] | 7.49 [7.11, 7.85] | 9.59 [9.17, 10.06] | 5.02 [4.68, 5.38] | 4.30 [3.93, 4.67] |
| RIT, fixed criterion (min) | 6° | 0.82 [0.57, 1.03] | 3.19 [2.53, 3.82] | 7.26 [6.93, 7.58] | 9.67 [9.23, 10.12] | 5.38 [5.09, 5.64] | 4.46 [4.16, 4.77] |
| Rod-cone break (min) | 2° | -2.75 [-3.92, -1.76] | -1.43 [-3.54, -0.11] | 4.71 [3.79, 5.56] | 6.51 [5.61, 7.42] | 0.39 [-0.58, 1.22] | 0.98 [0.16, 1.80] |
| Rod-cone break (min) | 4° | -5.07 [-6.30, -3.98] | -3.23 [-4.87, -1.78] | 3.39 [2.43, 4.23] | 5.51 [4.80, 6.11] | 0.58 [-0.03, 1.19] | 1.17 [0.63, 1.72] |
| Rod-cone break (min) | 6° | -5.65 [-6.82, -4.58] | -2.25 [-4.27, -0.79] | 2.34 [1.53, 3.05] | 5.03 [4.36, 5.61] | 0.13 [-0.43, 0.68] | 0.96 [0.40, 1.43] |
| S2 slope (log units/min) | 2° | -0.183 [-0.225, -0.150] | -0.128 [-0.169, -0.085] | -0.151 [-0.180, -0.128] | -0.152 [-0.181, -0.124] | -0.136 [-0.162, -0.114] | -0.168 [-0.204, -0.141] |
| S2 slope (log units/min) | 4° | -0.205 [-0.249, -0.169] | -0.142 [-0.177, -0.117] | -0.190 [-0.222, -0.164] | -0.191 [-0.220, -0.166] | -0.194 [-0.219, -0.172] | -0.198 [-0.225, -0.174] |
| S2 slope (log units/min) | 6° | -0.226 [-0.268, -0.192] | -0.192 [-0.233, -0.152] | -0.201 [-0.225, -0.179] | -0.201 [-0.223, -0.180] | -0.200 [-0.221, -0.179] | -0.215 [-0.242, -0.188] |
| Cone threshold (log units) | 2° | -0.83 [-0.88, -0.78] | -0.77 [-0.88, -0.65] | -0.80 [-0.84, -0.76] | -0.82 [-0.85, -0.78] | -0.84 [-0.87, -0.80] | -1.04 [-1.09, -0.98] |
| Cone threshold (log units) | 4° | -0.72 [-0.76, -0.67] | -0.69 [-0.78, -0.59] | -0.69 [-0.73, -0.66] | -0.70 [-0.73, -0.67] | -0.68 [-0.72, -0.65] | -0.88 [-0.92, -0.84] |
| Cone threshold (log units) | 6° | -0.60 [-0.64, -0.56] | -0.57 [-0.64, -0.49] | -0.53 [-0.58, -0.49] | -0.55 [-0.59, -0.51] | -0.59 [-0.63, -0.54] | -0.75 [-0.81, -0.69] |
| Final rod threshold (log units) | 2° | -2.06 [-2.14, -1.99] | -2.19 [-2.30, -2.04] | -2.16 [-2.23, -2.10] | -2.13 [-2.20, -2.05] | -2.09 [-2.16, -2.03] | -2.22 [-2.29, -2.16] |
| Final rod threshold (log units) | 4° | -2.33 [-2.37, -2.28] | -2.34 [-2.47, -2.24] | -2.40 [-2.44, -2.35] | -2.32 [-2.38, -2.27] | -2.33 [-2.38, -2.29] | -2.43 [-2.48, -2.39] |
| Final rod threshold (log units) | 6° | -2.41 [-2.46, -2.36] | -2.43 [-2.53, -2.34] | -2.46 [-2.51, -2.42] | -2.41 [-2.46, -2.36] | -2.43 [-2.48, -2.38] | -2.53 [-2.58, -2.49] |

#### Supplementary Table S2. Flash without vs with dilation

The table shows the paired posterior contrasts underlying comparing the inferred bleach equivalent of the flash bleach with and without pharmacological pupil dilation. Paired participants: posterior median [95% CrI] of the cohort median (RIT criterion -1.4 log units), by eccentricity

| Locus | n | Equivalent retinal illuminance, undilated / dilated | P(ratio < 1) | RIT difference, undilated - dilated (min) | P(difference < 0) |
| --- | --- | --- | --- | --- | --- |
| 2° | 17 | 0.64 [0.42, 0.96] | 0.9845 | -0.88 [-1.61, -0.08] | 0.9845 |
| 4° | 17 | 0.78 [0.65, 0.94] | 0.9970 | -0.63 [-1.10, -0.17] | 0.9970 |
| 6° | 17 | 0.75 [0.61, 0.88] | >0.999 | -0.82 [-1.30, -0.37] | >0.999 |

#### Supplementary Table S3. Leave-one-exam-out prediction error for the dark-adaptation parameters

For each parameter (rod intercept time, rod-cone break time, rod-phase slope [S2], cone threshold and final rod threshold), every exam was left out in turn and predicted from the remaining exams. The table reports the bias and the 95% range of the residuals (observed − predicted; bias ± 1.96 × SD of the residuals). Because each residual compares a single measurement with a model prediction rather than with a second measurement, the expected test–retest coefficient of repeatability is given as $1.96 \times \sqrt{2} \times$ SD of the residuals. Units are given per parameter.

| Parameter | Locus | n exams | Bias | 95% range of residuals (observed − predicted) | Coefficient of repeatability |
| --- | --- | --- | --- | --- | --- |
| RIT (min) | 2° | 118 | -0.00 | -5.04 to +5.04 | 7.13 |
| RIT (min) | 4° | 118 | -0.00 | -2.61 to +2.61 | 3.69 |
| RIT (min) | 6° | 118 | -0.00 | -2.28 to +2.28 | 3.23 |
| Rod-cone break (min) | 2° | 118 | +0.00 | -4.64 to +4.65 | 6.57 |
| Rod-cone break (min) | 4° | 118 | +0.00 | -4.21 to +4.21 | 5.96 |
| Rod-cone break (min) | 6° | 118 | +0.00 | -3.86 to +3.86 | 5.46 |
| S2 slope (log units/min) | 2° | 118 | +0.000 | -0.111 to +0.111 | 0.157 |
| S2 slope (log units/min) | 4° | 118 | +0.000 | -0.107 to +0.107 | 0.151 |
| S2 slope (log units/min) | 6° | 118 | +0.000 | -0.101 to +0.101 | 0.143 |
| Cone threshold (log units) | 2° | 118 | +0.00 | -0.24 to +0.24 | 0.34 |
| Cone threshold (log units) | 4° | 118 | +0.00 | -0.24 to +0.24 | 0.34 |
| Cone threshold (log units) | 6° | 118 | +0.00 | -0.26 to +0.26 | 0.36 |
| Final rod threshold (log units) | 2° | 118 | +0.00 | -0.30 to +0.30 | 0.42 |
| Final rod threshold (log units) | 4° | 118 | +0.00 | -0.22 to +0.22 | 0.31 |
| Final rod threshold (log units) | 6° | 118 | +0.00 | -0.22 to +0.22 | 0.31 |

#### Supplementary References S1.
